# Using longitudinal perioperative multiomics to predict acute kidney injury and atrial fibrillation after cardiac surgery

**DOI:** 10.64898/2026.12.11.26370209

**Authors:** Richard A Armstrong, Paul Yousefi, Ben Gibbison, Golam M Khandaker, Tom R Gaunt

**Author notes:** **Correspondence to:** Richard A Armstrong **Email:** **X:** @drrichstrong.

## Abstract

**Background:** Postoperative acute kidney injury (AKI) and atrial fibrillation (AF) are frequent complications of cardiac surgery. Current risk stratification tools rely on static preoperative variables and fail to account for the dynamic response to surgical trauma. We investigated whether integrating serum proteomics and/or metabolomics to capture perioperative trajectories improved the prediction of these outcomes.

**Methods:** We analysed data from 230 patients recruited to a single centre cardiac surgery biobank who underwent coronary artery bypass grafting or aortic valve replacement. Clinical data were combined with serum metabolomic and proteomic profiles measured pre- and postoperatively. Machine learning models were trained on baseline, postoperative, and perioperative change (“delta”) features to predict AKI and AF. For proteins associated with AKI, two-sample Mendelian randomisation (MR) tested causal relationships with both postoperative AKI and renal function (estimated glomerular filtration rate, eGFR).

**Results:** For AKI, the best-performing model combined clinical variables with five proteins measured 24 hours after surgery (AUC 0.79 ± 0.04, sensitivity 0.71 ± 0.07, specificity 0.71 ± 0.07), with a model based on perioperative change performing similarly (AUC 0.78 ± 0.05). Neither was a significant improvement over clinical models after correction for multiple testing (FDR p 0.24). Key predictors were the inflammatory proteins CXCL9, CD40, VEGFA and CCL25, which MR analyses suggested are raised by reduced renal function. On decision curve analysis, the postoperative proteomic model offered higher net benefit than the clinical model at all thresholds between 0.10 and 0.80, although the differences were small. Metabolomic data did not improve prediction of either outcome despite widespread perioperative change, and no omic data improved AF prediction over clinical models.

**Conclusions:** Serum proteomics measured after surgery may enhance AKI risk stratification by capturing both pre-existing differences and the biological response to surgery, although the study was likely underpowered to detect modest improvements after correction for multiple testing. MR suggests that several of these proteins rise due to reduced kidney function rather than causing AKI, supporting their role as early markers of renal dysfunction. This may allow impending AKI to be identified before creatinine rises.

## Background

Up to a third of patients will experience a major complication after cardiac surgery, with postoperative acute kidney injury (AKI) and atrial fibrillation (AF) among the most frequent [1,2], and each associated with increased morbidity, mortality and healthcare costs [2,3]. Furthermore, there is evidence that both may have a shared inflammatory component to their aetiology [4,5], supported by an observed increased risk of postoperative AF in patients with postoperative AKI [6]. Earlier identification of those at highest risk of these complications could allow clinicians to intervene proactively with the aim of improving outcomes.

Existing risk stratification tools for these complications of cardiac surgery, such as the Cleveland Clinic Score (CCS) for AKI [7] and the postoperative AF (POAF) score for AF [8] have been validated. While these scores can perform moderately well, they share a fundamental limitation of being constructed from static preoperative variables and fail to account for an individual’s dynamic response to the stress of surgery. The risk of AKI and AF may not simply be determined by stable baseline biology, but instead emerge as dynamic responses to surgical injury. Whilst standard clinical biomarkers measured after surgery can provide an indication of how an individual is responding to surgery, these can be relatively delayed and non-specific compared to the more granular data available in high-dimensional assays such as metabolomics and proteomics [9]. Such molecular profiling is increasingly accessible and cost-effective, and can provide insight into the pathways leading from surgical stress to postoperative outcomes [10,11]. By integrating longitudinal omics data across the perioperative period, it may be possible to move beyond conventional preoperative clinical risk markers and identify subclinical pathological states before they manifest clinically. This approach captures the interaction between surgical injury and patient response, combining risk prediction with pre-clinical detection, a dimension not addressed by current static risk models.

This study sought to explore the value of adding multiomic data (serum metabolomics and/or proteomics) to routinely measured clinical variables and biomarkers. Specifically, we assessed whether they provide additional predictive value at pre- and postoperative timepoints, including an assessment of response to surgery based on perioperative change. We also compared the performance of omic models to existing, validated predictive scores. Finally, for proteins which either showed a differential response to surgery in cases compared to controls or were selected by the best-performing predictive models, we used two-sample Mendelian randomisation (MR) to test whether they are likely to contribute causally to the outcome. MR is a type of instrumental variables analysis in which genetic predictors of the exposure of interest and of the outcome to be studied are identified from population level genetic association studies (genome-wide association studies, GWAS). These genetic instruments are then used to estimate the effect of the exposure (in this case protein levels) on the outcome (in this case postoperative AKI/AF) [12]. Compared to other observational methods, MR is less susceptible to unmeasured confounding and reverse causation as genetic variants are randomly assigned and fixed at conception [13].

## Methods

### Ethical approval

The OMACS study was approved by the East Midlands - Nottingham 2 Research Ethics Committee (REC reference 14/EM/1222) and all participants gave written informed consent for data storage and use for future research. The Metabolon metabolomics were generated under an additional ethics approval (North West - Preston Research Ethics Committee, REC reference 19/NW/0101). The additional assays and analyses performed as part of this study were approved by the University of Bristol Faculty of Health Sciences Research Ethics Committee (Olink proteomic assays reference 23407; Nightingale Health metabolomic assays reference 28273).

### Study participants

This study used samples and data collected as part of the Outcome Monitoring After Cardiac Surgery (OMACS) study [14]. OMACS recruited adult cardiac surgery patients at University Hospitals Bristol and Weston NHS Foundation Trust from May 2016 to May 2022 with the purpose of storing clinical and biological samples for future research. The OMACS participants in this study were a cohort of 230 patients identified for existing case-control studies of postoperative AKI and AF after isolated coronary artery bypass grafting (CABG) or aortic valve replacement (AVR, with or without CABG). As such, the cohort was enriched for both outcomes: 70 patients developed AKI only; 70 developed AF only; 45 developed both AKI and AF; and 45 developed neither complication.

### Clinical dataset

Clinical variables were those routinely collected from the UK National Adult Cardiac Surgery Audit (NACSA) [15] including demographics and baseline measurements (age, sex, height, weight, ethnic group, smoking status, creatinine), comorbidities (hypertension, diabetes management, pulmonary disease, extracardiac arteriopathy), cardiac-surgery specific risk factors (angina status, dyspnoea status, left ventricular ejection fraction, preoperative heart rhythm, previous myocardial infarction) and surgical details (operation type, operative urgency, on- or off-pump surgery, and cardiopulmonary bypass and aortic cross-clamp durations) (full details in Supplementary Table 1). Postoperative creatinine was extracted from the cardiac intensive care unit patient record where available.

### Omics datasets

Multiomic data included serum metabolomic and proteomic assays sampled preoperatively and postoperatively (2 hours for metabolomic data, 24 hours for proteomic data). To comprehensively chart the widespread metabolic shifts that occur in response to surgery, we leveraged two complementary analytical approaches: untargeted mass spectrometry via the Metabolon platform (ultra-high-performance liquid chromatography-tandem mass spectrometry, UPLC-MS/MS) for deep biochemical coverage [16], and high-throughput nuclear magnetic resonance (NMR) spectroscopy via Nightingale Health for detailed lipoprotein and systemic biomarker profiling [17]. For proteomic data, we focused on inflammatory pathways by using the Olink Target 96 Inflammation Panel, a proximity extension assay (PEA) technique which measures 92 inflammation-related protein biomarkers [18]. Using commercially available platforms such as these reflects potential adoption in clinical practice while facilitating comparison with existing literature. Untargeted metabolomic profiling was performed for all 230 participants as part of the prior study described above. For the targeted metabolomic and proteomic assays conducted specifically for this study, profiling was restricted to a randomly selected subset of 220 participants due to resource constraints.

### Outcome measures

As a preliminary step we sought to characterise the global multiomic response to cardiac surgery across the whole cohort. We then focused on two primary postoperative outcomes collected in the OMACS study dataset: AKI and AF. AKI was defined as a composite of stages 1,2 and 3 of the Kidney Disease: Improving Global Outcomes (KDIGO) criteria [19] and AF as new-onset atrial fibrillation, diagnosed on electrocardiogram.

### Data preprocessing

Clinical variables missing in more than 10% of participants were omitted (preoperative and postoperative creatinine and the bypass variables were retained regardless), and individuals with missing data for more than 80% of features were excluded. Clinical numerical variables were centred and scaled after iterative imputation of missing values (Bayesian ridge regression). Categorical data were one-hot encoded with missing values imputed with a constant (‘missing’).

All omic feature sets (untargeted metabolomics, targeted metabolomics, proteomics) were prepared for analysis using the *metaboprep* package (version 2) with default parameters [20]. For untargeted metabolomics (Metabolon), missing values were imputed using the sample median before rank-based inverse normal transformation was applied. Xenobiotics were excluded from the *metaboprep* pipeline and recategorised, alongside features with more than 20% missing values, as binary variables: present (1) or absent (0). The Nightingale Health metabolomic panel contains multiple ratio or percentage fields which are derived from the values of other markers. To reduce dimensionality and collinearity between features we restricted the dataset to the 170 directly measured biomarkers, removing 77 ratio and percentage fields. The remaining features were log-transformed, then centred and scaled. Missing values were imputed with the biomarker mean (0). For proteomic data, missing values were imputed with the biomarker mean then rank-based inverse normal transformation was applied. For untargeted metabolomic and proteomic data, features correlated at |r| > 0.9 with another feature were removed (79 metabolites; no proteins), leaving 1,054 untargeted metabolites and 92 proteins for model development.

### Global response to surgery

To characterise the systemic impact of surgery, a paired analysis was performed comparing preoperative (baseline) and postoperative levels for all multiomic features with <10% missing values. Paired t-tests on log_2_-scale data were used to identify significant changes for continuous biomarkers. To account for multiple testing, p-values were adjusted using the Benjamini-Hochberg False Discovery Rate (FDR) procedure, with significance defined as an FDR-adjusted p-value (FDR p) less than 0.05. Where no results met the FDR threshold, a nominal raw p-value threshold of 0.05 was also considered.

### Differential response in cases vs controls

We evaluated whether perioperative change in omic biomarkers (‘delta’, defined as postoperative levels minus preoperative level) differed between participants with and without the postoperative complications of interest. Differences in delta between cases and controls were tested by linear regression of each feature’s delta on outcome, adjusted for procedure type (CABG vs other), on- vs off-pump surgery and cardiopulmonary bypass duration. To distinguish differences present before surgery from differences in response to surgery, cases and controls were also compared at the preoperative and postoperative timepoints by linear regression of each feature’s level on outcome, adjusted for procedure type and on- vs off-pump surgery, and additionally for cardiopulmonary bypass duration after surgery. To assess whether bypass itself drove the perioperative response, we also tested the association of each protein’s delta with on- versus off-pump surgery, cardiopulmonary bypass duration and aortic cross-clamp duration. Metabolites analysed as detected/not detected were tested by logistic regression. Statistical significance was defined at a FDR of 0.05. For untargeted metabolomic data, sub-pathway enrichment analysis was conducted via over-representation analysis (ORA) [21] using Fisher’s Exact Test. We used all assay-detected compounds as the background set with pathway annotations as defined by Metabolon, selected differentially abundant metabolites based on a nominal p-value threshold of 0.05 and significant sub-pathways were those surviving multiple testing correction at a FDR < 0.05.

### Existing prediction tools

To provide a benchmark based on existing validated tools we calculated the Cleveland Clinic Score (CCS) for AKI [7] and the postoperative AF (POAF) score for AF [8] for all participants. The CCS predicts severe AKI requiring dialysis using a weighted sum derived from the values of ten preoperative variables: sex, congestive heart failure, left ventricular ejection fraction (LVEF), preoperative intra-aortic balloon pump (IABP) use, chronic obstructive pulmonary disease (COPD), insulin-dependent diabetes, previous cardiac surgery, emergency surgery, type of surgery and preoperative creatinine. The POAF score is based on age, COPD, estimated glomerular filtration rate, emergency surgery, IABP use, LVEF and type of surgery. The weights for each score and mapping of values from the OMACS dataset can be found in Supplementary Tables 2 and 3.

### Model development

Elastic net logistic regression and random forest classifiers were trained independently for each outcome and feature set for three timepoints: baseline (preoperative), postoperative (2 hours or 24 hours) and perioperative change (‘delta’, calculated as the postoperative minus the preoperative value). The feature sets were: ‘clinical’, which included only the clinical variables listed above with no additional omic features; ‘omic-only’, which included the omic data (metabolomic, proteomic or both) without clinical variables; and ‘combined’, which included both the clinical variables and omic features (metabolomic, proteomic or both).

For omic-only and combined (clinical plus omic) models, omic feature selection was performed using SelectKBest with k values of 5, 10, 20 and 50. SelectKBest selects the top k features based on ANOVA F-values and was used to reduce dimensionality in model development. The clinical variables and selected omic features then entered model training. All clinical and combined models were adjusted for cardiopulmonary bypass: on- versus off-pump surgery was included at every timepoint, and cardiopulmonary bypass and aortic cross-clamp durations (zero for off-pump procedures) were added at the postoperative and delta timepoints, as these are known only after surgery. Postoperative creatinine was included in clinical and combined models at the postoperative and delta timepoints, reflecting the information available to clinicians at that stage. Preprocessing, feature selection and model training were undertaken within a repeated stratified k-fold cross-validation framework using 20 repeats of 3 splits. Due to the limited sample size fixed values were used for model hyperparameters (see Supplementary Table 4 for values used). As the study population was an enriched sample with approximately 50% case prevalence, predicted probabilities were recalibrated to the expected population incidence (25% for AKI and 35% for AF, the incidence in the broader OMACS population [22]) using prior correction [23].

### Model evaluation

All models were evaluated based on area under the receiver operating characteristic curve (AUC), sensitivity (recall) and specificity, averaged over 60 cross-validation folds. Sensitivity and specificity were calculated at a probability threshold of 0.5 applied to the uncalibrated predicted probabilities. For each outcome, timepoint and feature set, the best-performing configuration (algorithm and, for omic and combined models, k) was defined as that with the highest mean cross-validated AUC among configurations with mean sensitivity ≥ 0.10, with ties broken by sensitivity and then average precision. The incremental benefit of integrated omic features was assessed by comparing the AUC of the best-performing combined (clinical plus omic) model with that of the best-performing clinical model at each timepoint, using the corrected resampled t-test [24]. P-values were adjusted across timepoints within each outcome and feature set using the Benjamini-Hochberg False Discovery Rate (FDR) procedure, with statistical significance defined as a FDR < 0.05. Calibration, decision curve and severity stratification analyses were performed for the best-performing combined model at the postoperative and ‘delta’ timepoints, each compared with the best-performing clinical model at the same timepoint. SHAP (Shapley Additive exPlanations) values were calculated for the best-performing models to aid interpretability (tree SHAP for random forest, linear SHAP for elastic net models). The best-performing elastic net model was refitted on all participants to report its coefficients, and its stability was assessed in 500 bootstrap resamples, repeating protein selection in each. Model calibration was evaluated out-of-fold using calibration intercept (calibration-in-the-large), calibration slope, Brier score and Expected Calibration Error (ECE).

Given each model could select different ‘best’ omic biomarkers during training, selection consistency was assessed, defined as the proportion of models (across 60 cross-validation folds) in which each metabolite or protein was included (e.g. 1.0 if selected in all models, 0.5 if selected in 30 of 60 models). These were compared across timepoints at a common number of selected features (k = 10) to explore whether the importance of specific molecules varied.

The discriminatory performance of the CCS was compared with the best-performing clinical and combined models for AKI at the postoperative and ‘delta’ timepoints, and that of the POAF score with the clinical and combined ‘delta’ models for AF, using the corrected resampled t-test across the same cross-validation folds. To determine whether the predicted probabilities from the best-performing AKI model were able to stratify disease severity, the study population was considered as three clinical tiers: no AKI; mild AKI (stage 1); severe AKI (stage 2–3). Predicted probabilities across these groups were then compared as follows: between severe cases and mild cases, and between severe cases and all non-severe individuals (mild cases and controls) using the Mann-Whitney U test; and across all three tiers, using the Kruskal-Wallis test. To assess potential outcome leakage from the inclusion of postoperative creatinine in AKI models, we applied the KDIGO serum creatinine criteria to each participant’s paired pre- and postoperative values, and assessed the discrimination for AKI of preoperative creatinine, postoperative creatinine and the absolute and relative change between them.

### Decision curve analysis

For combined clinical plus omic models where the evaluation suggested improved performance over clinical models, decision curve analysis (DCA) was used to explore the net benefit of applying the model at different probability thresholds, compared to alternatives of treating all patients and treating no patients [25]. Given the study cohort was an enriched sample (approximately 50% prevalence of each outcome) we adjusted the net benefit based on the actual incidence rates of 25% for AKI and 35% for AF in the broader OMACS population [22].

### Mendelian randomisation

Proteins were taken forward for post-hoc Mendelian randomisation (MR) analyses if their perioperative change differed between AKI cases and controls (FDR p < 0.05) or if they were selected in more than half of the cross-validation folds of the best-performing AKI model. We performed two-sample MR analyses to explore whether these proteins are likely to contribute causally to AKI, or instead change as a consequence of reduced kidney function, using both postoperative AKI and estimated glomerular filtration rate (eGFR) as outcomes. MR was restricted to outcomes and omic modalities for which omic data improved discrimination over clinical models.

MR uses genetic variants associated with exposures and outcomes as proxies. For an instrument to be valid it must be: 1) reliably associated with the exposure (relevance assumption); 2) independent of unobserved confounders that influence both exposure and outcome (independence assumption); 3) associated with the outcome only through the exposure (exclusion-restriction) [13]. The protein instruments were cis protein quantitative trait loci (cis-pQTL): variants within 1 Mb of the encoding gene, which are less likely than variants elsewhere in the genome to act through pleiotropic pathways. The primary source was the SCALLOP consortium genome-wide meta-analysis of the Olink Target 96 Inflammation panel, the platform used in this study [26]. Instruments for FGF-23 were taken from the deCODE study (SomaScan platform) [27]. For each protein, we selected all variants within 1 Mb of the encoding gene at p < 5 x 10^-8^ with minor allele frequency ≥ 0.01, clumped for independence (r^2^ < 0.001 within 10,000 kb). Where the strongest variant was absent from the reference panel it was used as the sole instrument. No cis-pQTL instrument was available for TNF-alpha in SCALLOP or deCODE (no variant within 100 kb of TNF, which lies in the major histocompatibility complex, reached p < 5 x 10^-8^). Effect alleles were oriented to the protein-increasing allele, and instrument strength was summarised with the F-statistic. The F-statistic tests the strength of the association between the genetic instrument and the exposure itself, with weak instruments tending to bias the results towards the null in a two-sample MR setting such as this [28]. An F-statistic >10 indicates that the level of weak instrument bias is likely to be small [12].

Genetic association data for AKI came from a genome-wide association study (GWAS) of postoperative AKI in UK Biobank (2,999 cases, 134,846 controls) [29]. Cases were included if they had a first diagnosis of acute kidney injury (ICD-10 code N17) within 30 days of major surgery. Controls were participants undergoing major surgery without the occurrence of postoperative AKI. GWAS was adjusted for age, sex and first ten genetic ancestry principal components. Data for kidney function came from a European-ancestry GWAS meta-analysis of creatinine-based eGFR from the CKDGen consortium and UK Biobank [30]. Instruments missing from a GWAS were replaced by a proxy in linkage disequilibrium (r^2^ ≥ 0.8, 1000 Genomes European panel, LDlinkR [31]), with the proxy’s alleles mapped to those of the original variant.

For effects of proteins on AKI and eGFR, we used the Wald ratio for single instruments and the inverse-variance weighted (IVW) method otherwise [32], with Cochran’s Q for heterogeneity where there were two or more instruments and MR-Egger and the weighted median where there were three or more. Palindromic variants were aligned assuming forward-strand reporting in all data sources. For AKI, we calculated the minimum odds ratio detectable with 80% power at α = 0.05 for each protein [33], and checked the direction of effect with the Steiger test [34].

For effects of AKI and eGFR on protein levels (reverse MR), full summary statistics were taken from SCALLOP and deCODE. No variant reached genome-wide significance for AKI, so AKI instruments were variants with p < 5 x 10^-6^; eGFR instruments were variants with p < 5 x 10^-8^. Both sets were restricted to variants with minor allele frequency ≥ 0.01 and clumped as above. Instruments within 1 Mb of the gene encoding the outcome protein were excluded. IVW was the primary method, with MR-Egger, weighted median and simple and weighted mode estimators, Cochran’s Q, the MR-Egger intercept and leave-one-out analyses as sensitivity analyses. Reverse estimates are reported in standard deviations (SD) of protein per 10% lower eGFR and per doubling of the odds of AKI. P-values were adjusted with the Benjamini-Hochberg FDR procedure within each analysis (direction, trait and instrument set), with significance defined as FDR < 0.05. The MR analyses are reported in line with the STROBE-MR guidelines [35].

Omic and predictive modelling analyses were performed in Python (3.6.8) with scikit-learn (0.24.2) for preprocessing, Elastic Net and random forest classifier models, and scipy.stats (1.5.4) and statsmodels (0.12.2) for model evaluation. Mendelian randomisation analyses were performed in R (4.5.0) with TwoSampleMR (0.6.25) [32], ieugwasr (1.1.0) and LDlinkR (1.4.0) [31]. The study is reported in line with the TRIPOD+AI statement [36].

## Results

All 230 individuals had at least one form of omic data at one or more timepoints with postoperative AF and AKI each occurring in 50% (Table 1). Omics data were preprocessed as described above with the resulting sample sizes for each modality shown in Figure 1. Case-control comparisons for each outcome are in Supplementary Tables 5 and 6 and details of samples and features removed by the QC process and modelling filters are in Supplementary Table 7. Serum proteomic and metabolomic data both showed widespread perioperative change. Proteomic data confirmed the expected inflammatory response to surgery with statistically significant changes seen in 69 (76.7%) of the 90 proteins analysed (FDR-adjusted p-value < 0.05; Supplementary Table 8, Figure 2 Panel A). The metabolomic profiling mirrored this with evidence of a highly coordinated metabolic shift: 798/915 (87.2%) biomarkers from the untargeted analysis and 157/170 (92.4%) from the NMR panel showed significant pre- to postoperative changes (Supplementary Tables 9–10, Figure 2 Panels B–C).

**Table 1.** Participant characteristics for the whole cohort. Values are mean (standard deviation), number (percentage) or median (interquartile range).

| **Characteristic** | **N = 230** |
|---|---|
| **Age (years)** | 68 (9) |
| **Sex** |  |
| Female | 51 (22%) |
| Male | 179 (78%) |
| **BMI (kg/m<sup>2</sup>)** | 29.1 (5.0) |
| Unknown | 15 |
| **Ethnic group** |  |
| Black or Black British - Caribbean | 1 (0.6%) |
| Other - Not Stated | 42 (27%) |
| White - Other Background | 2 (1.2%) |
| White - British | 113 (72%) |
| Unknown | 72 |
| **Baseline creatinine (µmol/L)** | 86 (74, 100) |
| Unknown | 17 |
| **Smoking status** |  |
| Current smoker | 17 (8.2%) |
| Ex smoker | 101 (49%) |
| Never smoked | 90 (43%) |
| Unknown | 22 |
| **Diabetes (insulin dependent)** | 19 (9.0%) |
| Unknown | 19 |
| **Pre-operative heart rhythm** |  |
| Sinus | 197 (86%) |
| Other | 33 (14%) |
| **Left ventricular ejection fraction category** |  |
| <30% | 11 (5.3%) |
| 30-50% | 57 (27%) |
| >50% | 140 (68%) |
| Unknown | 22 |
| **Canadian Cardiovascular Society angina class 4** | 16 (7.5%) |
| Unknown | 17 |
| **New York Heart Association class** |  |
| 1 | 35 (17%) |
| 2 | 104 (49%) |
| 3 | 70 (33%) |
| 4 | 3 (1.4%) |
| Unknown | 18 |
| **History of pulmonary disease** | 28 (12%) |
| **History of hypertension** | 172 (82%) |
| Unknown | 20 |
| **Procedure type** |  |
| CABG | 172 (75%) |
| Other | 58 (25%) |
| **Elective surgery** | 105 (48%) |
| Unknown | 13 |
| **Cardiopulmonary bypass (on-pump)** | 187 (81%) |
| **Bypass time, on-pump patients (min)** | 91 (70, 110) |
| Unknown | 43 |
| **Cross-clamp time, on-pump patients (min)** | 60 (46, 78) |
| Unknown | 44 |
| **Previous myocardial infarction** |  |
| No previous MI | 135 (66%) |
| > 90 days | 13 (6.3%) |
| 31-90 days | 7 (3.4%) |
| 1-30 days | 51 (25%) |
| Unknown | 24 |
| **Previous cardiac surgery** | 2 (0.9%) |
| Unknown | 17 |
| **Extracardiac arteriopathy** | 31 (15%) |
| Unknown | 24 |
| **Available omic data (any timepoint)** |  |
| Metabolomic (targeted) | 220 (96%) |
| Metabolomic (untargeted) | 228 (99%) |
| Proteomic | 219 (95%) |
| **Postoperative complications** |  |
| Atrial fibrillation | 115 (50%) |
| Acute kidney injury | 115 (50%) |

**Figure 1.**
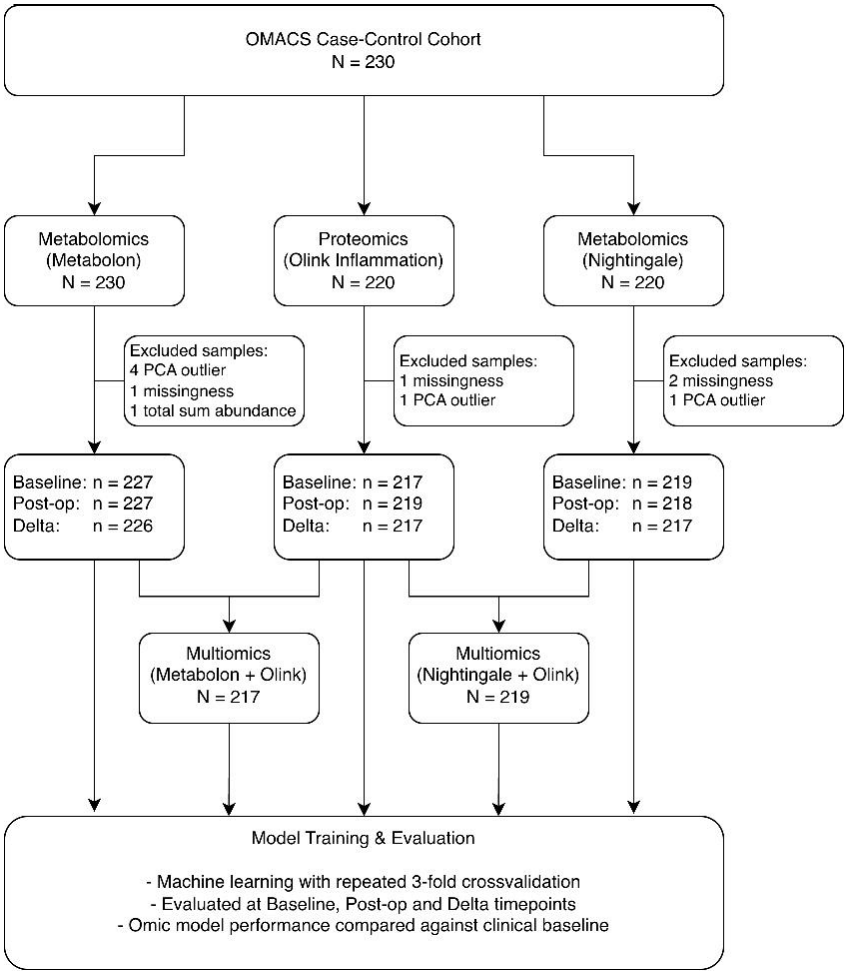
Participant flow diagram with omic data preprocessing.

**Figure 2.**
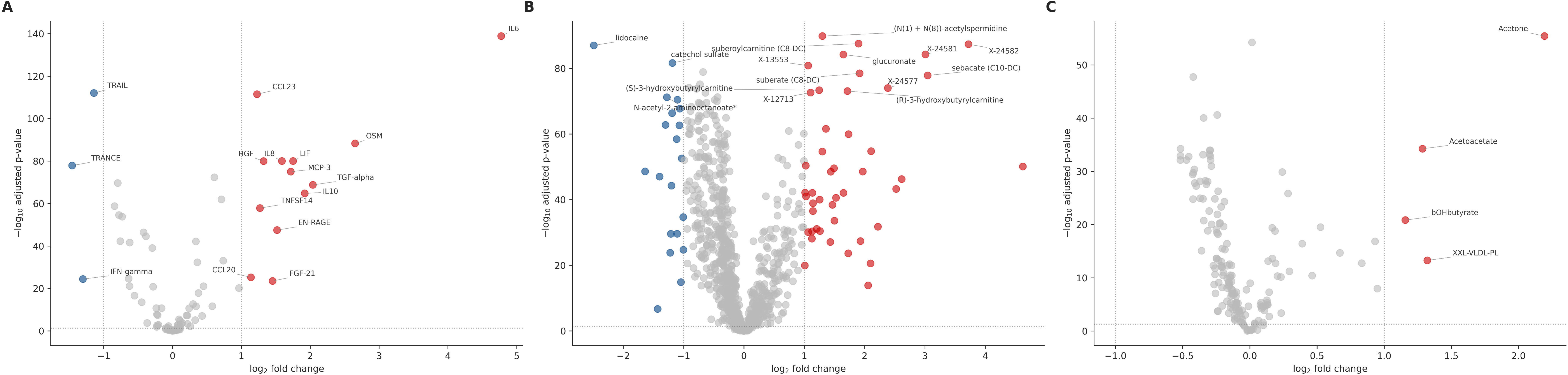
Volcano plots showing perioperative fold change in (A) protein levels, (B) Metabolon metabolite levels and (C) Nightingale Health metabolite levels against - log_10_ transformed adjusted p-value. Horizontal dotted line represents an adjusted p-value of 0.05, vertical dotted lines represent two-fold change (log_2_ fold change of -1 and 1). Red points show features that increased by more than two-fold and blue points features that decreased more than two-fold, both with FDR p < 0.05. All highlighted features are labelled in A and C; in B, labels shown for top 15 metabolites by -log_10_ adjusted p-value.

### Acute kidney injury

Postoperative AKI occurred in 115 (50%) individuals. Thirteen inflammatory proteins showed significant differences in average change (delta) between cases and controls after adjustment for procedure type and cardiopulmonary bypass (FDR p < 0.05; Figure 3, Supplementary Table 11). Adjustment changed these estimates by less than 7%, and all remained significant in a sensitivity analysis replacing bypass duration with cross-clamp duration. No protein’s perioperative change was itself associated with on- versus off-pump surgery, bypass duration or cross-clamp duration (all FDR p > 0.1; Supplementary Table 11). In the Metabolon analysis, whilst no individual metabolites survived correction for multiple testing (all FDR p > 0.05), a total of 81 metabolites reached a nominal significance threshold of raw p-value < 0.05 (Supplementary Table 12). No sub-pathway showed significant enrichment after correction for multiple pathway testing. The most enriched were drug metabolites (analgesics and anaesthetics), tobacco metabolites and leucine, isoleucine and valine metabolism (FDR p 0.13, 0.13 and 0.15; Supplementary Table 13). Within the Nightingale Health panel, eleven metabolites reached a nominal p-value threshold of 0.05 but FDR p was > 0.05 for all biomarkers (Supplementary Table 14).

**Figure 3.**
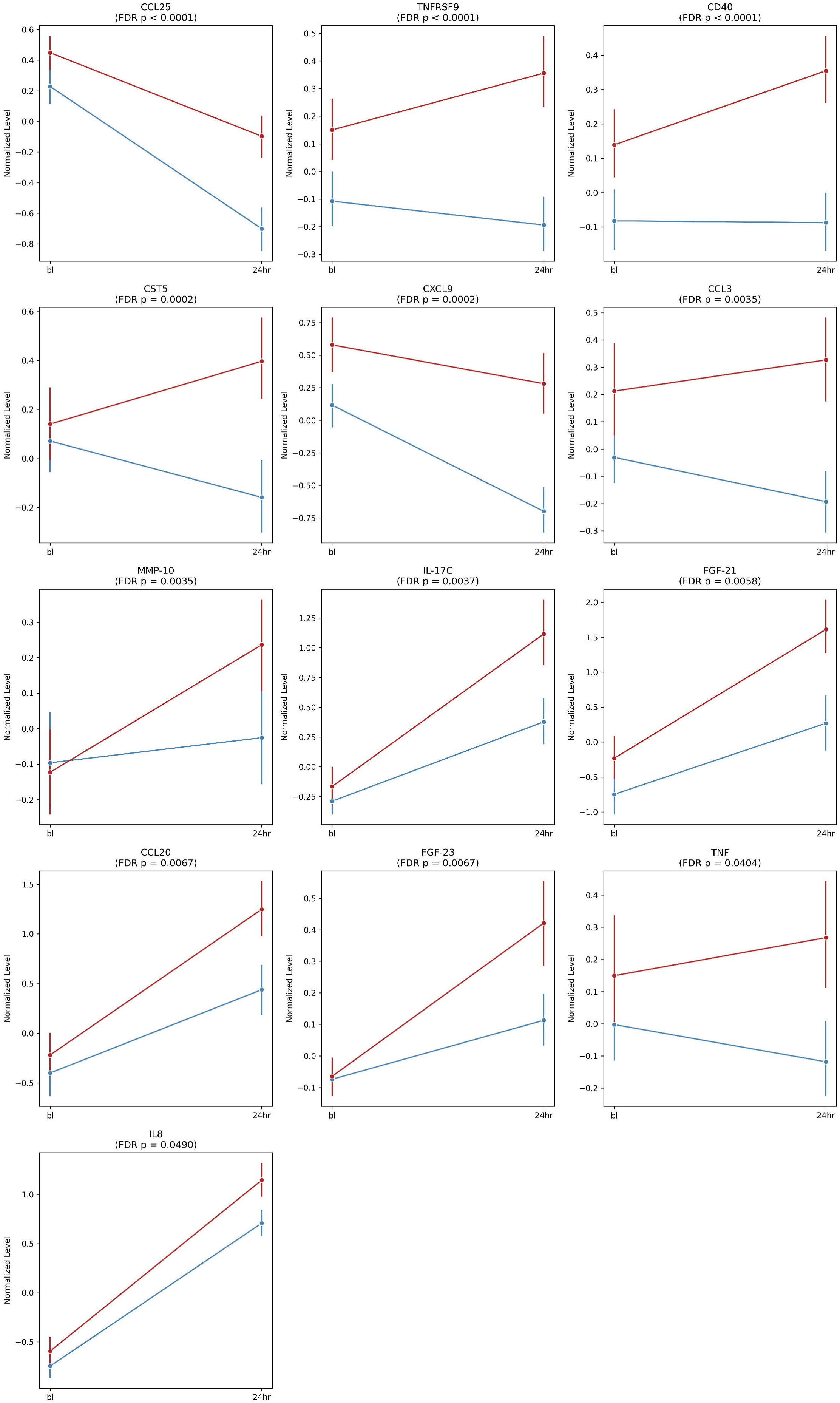
Pre to postoperative change in mean protein level in cases (red lines) and controls (blue lines) for those meeting an FDR p threshold of 0.05. Points are unadjusted means with bars representing 95% confidence interval. FDR-adjusted p-values are from linear regression of the change on outcome, adjusted for procedure type, on- vs off-pump surgery and cardiopulmonary bypass duration.

Preoperative clinical predictive models performed well (AUC 0.74 ± 0.05, sensitivity 0.64 ± 0.09 and specificity 0.73 ± 0.07) and were not improved by the addition of omic data (Supplementary Tables 15–19). The best performance was seen for the combined elastic net model at the postoperative (24-hour) timepoint with five proteins (AUC 0.79 ± 0.04, sensitivity 0.71 ± 0.07, specificity 0.71 ± 0.07; Supplementary Table 15). The best ‘delta’ model based on the pre- to postoperative change in protein levels performed similarly (random forest with ten proteins; AUC 0.78 ± 0.05, sensitivity 0.69 ± 0.08, specificity 0.71 ± 0.08). Neither was a statistically significant improvement over the clinical model at the same timepoint after controlling for multiple testing (FDR p 0.24 for both), though both outperformed the Cleveland Clinic Score (CCS) (AUC 0.60, FDR p < 0.001 for both; Figure 4). The postoperative model was well calibrated in cross-validation (intercept −0.009, slope 0.83, Brier score 0.184, ECE 0.066; Supplementary Figure 1), with a slope slightly below 1 indicating marginally over-extreme predictions. The corresponding clinical model’s predictions were compressed towards the mean (intercept 0.025, slope 1.87, Brier score 0.209, ECE 0.080), as were those of the random forest ‘delta’ model (slope 1.63; intercept 0.028, Brier score 0.193, ECE 0.093), a common pattern with random forest models [37]. The addition of metabolomic data did not improve performance at any timepoints (Supplementary Tables 16–17). Adding multiomic data (proteomic plus untargeted or targeted metabolomics) resulted in performance improvements at the postoperative and delta timepoints, but these were not statistically significant (FDR p 0.19–0.41, Supplementary Tables 18–19).

**Figure 4.**
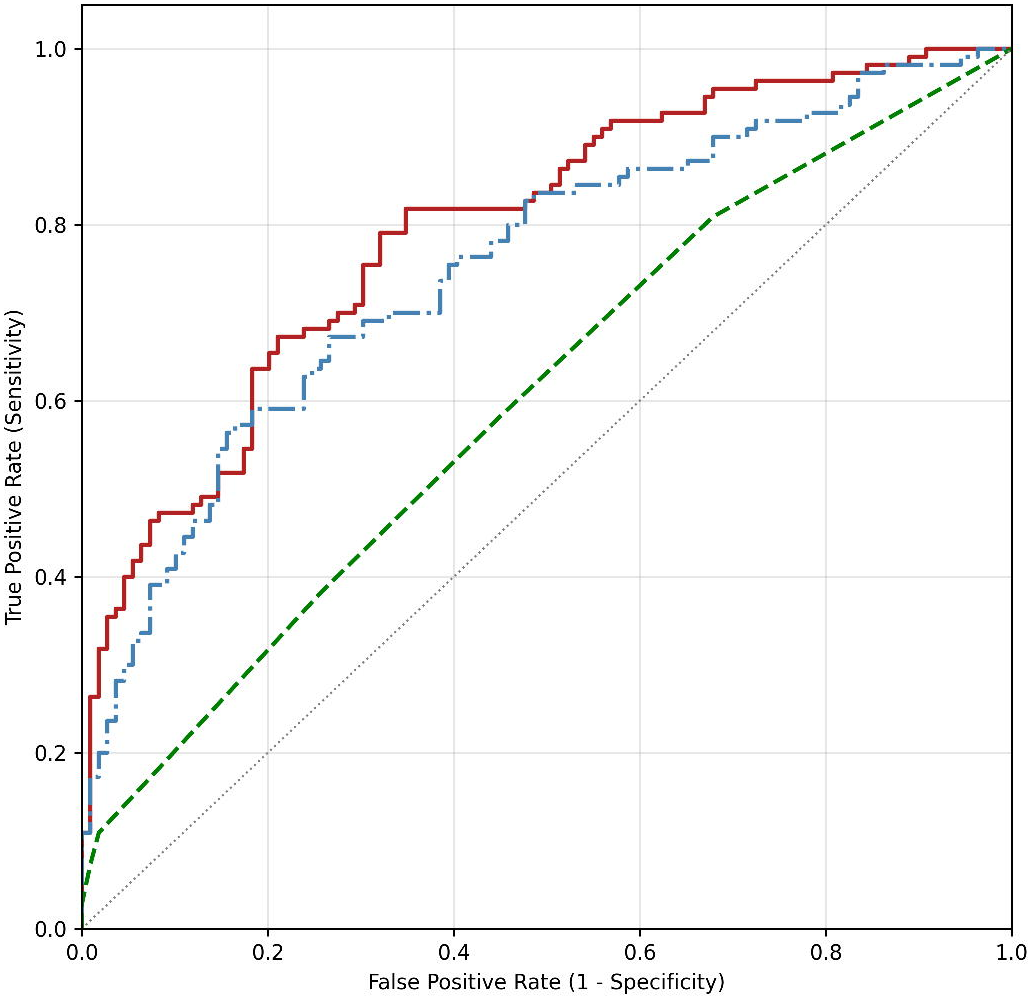
Receiver operating characteristic curves for Cleveland Clinic Score (green dashed line) and postoperative clinical (blue dot-dash line) and combined (clinical plus proteomics, red line) predictive models for acute kidney injury. Performance shown for best-performing model (elastic net with five proteins). The grey dotted line represents an area under the curve of 0.5.

During training of the best-performing postoperative AKI model, five proteins were selected in each cross-validation fold (k=5). CXCL9, CD40 and TNFRSF9 were selected in 97% of cross-validation models, VEGFA in 88% and CCL25 in 73%, and no other protein in more than 22% (Supplementary Table 20). Those five proteins were selected in the final model refit on all participants, though the elastic net algorithm shrunk the coefficient for TNFRSF9 to zero (Supplementary Table 21). The results over 500 bootstrap resamples mirrored those seen in the cross-validation folds with CD40, CXCL9 and TNFRSF9 selected in 85–89%, VEGFA in 73% and CCL25 in 64%, and no other protein in more than 22%. The median coefficient was positive for each protein except TNFRSF9, whose coefficient was centred on zero (Supplementary Table 22). On feature importance, CXCL9 and CD40 were the most influential features after operative urgency (Supplementary Figure 2). The ‘delta’ models selected a wider set, performing best with ten proteins (k=10). Nine proteins were selected in more than half of cross-validation folds (Supplementary Table 20), and all ten proteins of the refitted ‘delta’ model ranked among its 13 most influential features (Supplementary Figure 3).

A postoperative protein level reflects both the preoperative level and the response to surgery. To separate these, we compared cases and controls before surgery, after surgery and in perioperative change (Supplementary Table 20). Of the five proteins selected in the final elastic net model, three showed significant differences between cases and controls at all timepoints, with higher preoperative levels in cases which rose further after surgery (TNFRSF9, CD40 and CXCL9; all FDR-adjusted p-values ≤0.02). VEGFA was higher in cases than controls before and after surgery (FDR-adjusted p-values 0.01 and 2.2 x 10^-8^ respectively) but did not differ in perioperative change (FDR-adjusted p=0.36), whilst CCL25 did not differ significantly before surgery (FDR-adjusted p=0.05) but showed a greater increase to a higher postoperative level in cases (FDR-adjusted p-values 6.4 x 10^-7^ and 1.4 x 10^-8^ respectively). The wider set of proteins selected in the best-performing ten-protein ‘delta’ models also tended to follow these patterns (Figure 5). Proteins that differed before surgery were selected in 40–92% of preoperative models, whereas proteins that differed only after surgery and in perioperative change (‘response’ proteins) were selected in at most 30%. Subtracting the preoperative level shifted selection towards the response proteins. VEGFA was selected in 88–100% of postoperative models but only 0–2% of ‘delta’ models, whereas MMP-10 and FGF-23 were selected in 0–5% of postoperative models but 32–88% of ‘delta’ models.

**Figure 5.**
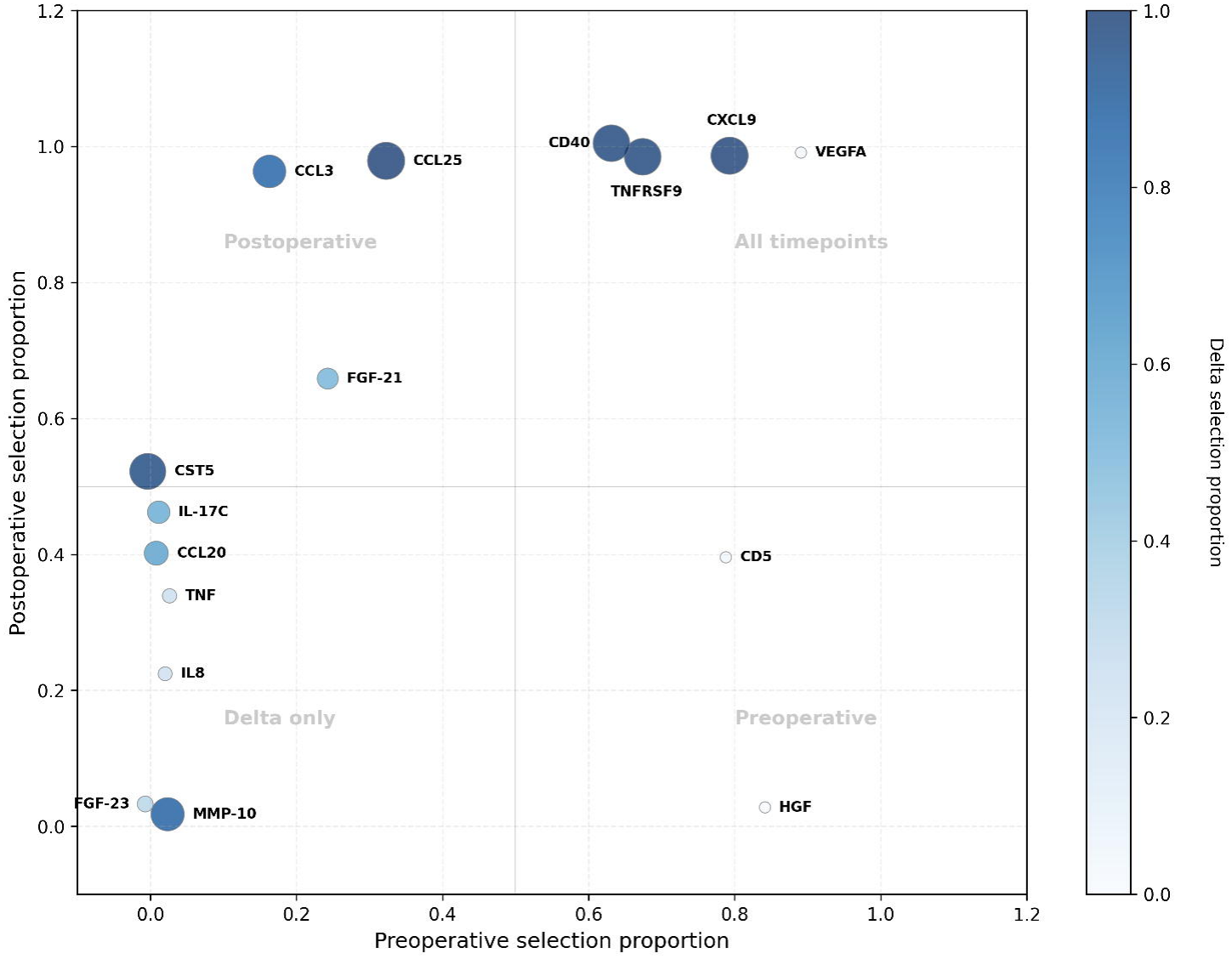
Consistency of protein selection in models at different timepoints (all k=10). The x- and y-axes show selection proportion in preoperative and postoperative models respectively, and the lines at 0.5 divide the plot into four quadrants. Point size and colour darkness increase with ‘delta’ selection proportion. Proteins shown are those whose perioperative change differed between cases and controls, or that were selected in at least half of the models at any timepoint. Random jitter was applied to x and y positions to improve visibility.

We then assessed whether the best-performing postoperative model’s predictions scaled with AKI severity. Among the 219 participants with postoperative proteomic data (109 (49.8%) without AKI, 84 (38.4%) with stage 1 and 26 (11.9%) with stage 2– 3 AKI), the predicted probability of AKI increased with increasing AKI severity (median (IQR) controls 0.14 (0.06–0.28), AKI Stage 1 0.35 (0.22–0.65), AKI Stage 2–3 0.73 (0.32–0.88); p = 1.0 x 10^-13^; Supplementary Figure 4). Predicted probabilities were higher in severe than in mild cases (p = 0.018), and discrimination for severe AKI was similar to that for all AKI (AUC 0.76 vs 0.79). For the ‘delta’ model, probabilities also rose with severity (p = 2.3 x 10^-12^) but did not differ between mild and severe cases (p = 0.44; AUC for severe AKI 0.69).

Of participants with both pre- and postoperative creatinine values (89 of 115 cases and 96 of 115 controls), only one case and one control met the KDIGO serum creatinine criteria at the postoperative timepoint (Supplementary Table 23). Postoperative creatinine alone showed similar discrimination for AKI to preoperative creatinine (AUC 0.62 for both), and neither the absolute nor the relative change in creatinine discriminated between cases and controls (AUC 0.46 and 0.48 respectively) suggesting a low likelihood of outcome leakage affecting model performance.

The net benefit of applying the best-performing postoperative model was assessed through decision curve analysis, using the broader OMACS population AKI incidence of 25% [22]. The combined model showed net benefit over treating all or no patients from a threshold probability of approximately 0.07 up to 0.8, and the clinical model from approximately 0.13 to 0.60. The combined model’s net benefit was higher than the clinical model’s at every threshold from 0.10 to 0.8, by up to 0.06 (Figure 6). The ‘delta’ combined model showed net benefit from approximately 0.09 to 0.65; its curve crossed the clinical model’s, being lower between 0.27 and 0.36, with differences between −0.02 and 0.04 (Supplementary Figure 5).

**Figure 6.**
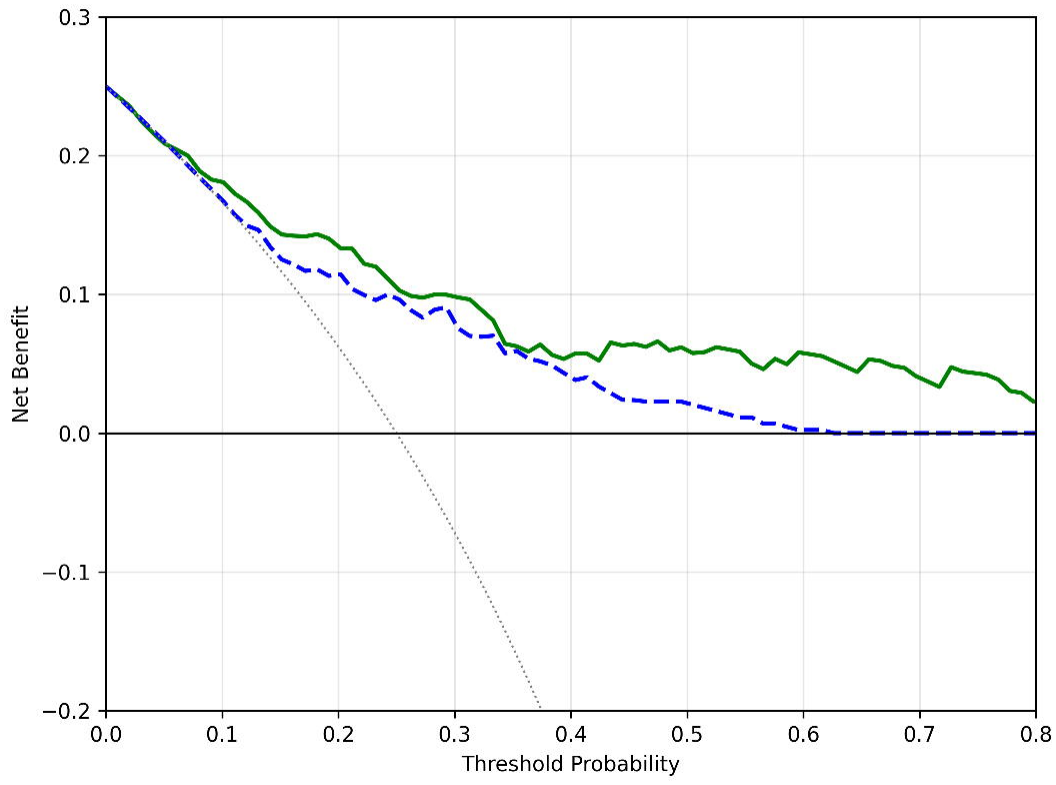
Decision curve analysis for postoperative acute kidney injury. Green line: combined clinical and proteomic model at the postoperative (24-hour) timepoint. Blue dashed line: clinical model at the same timepoint. Dotted black line: treat all. Solid black line: treat none.

### Atrial fibrillation

Postoperative AF occurred in 115 (50%) individuals. No individual proteins or metabolites showed statistically significant differences in perioperative change when comparing cases and controls, after correction for multiple testing. At a nominal (uncorrected) p-value threshold of 0.05, four proteins, 21 Metabolon and 24 Nightingale Health metabolites showed differences between cases and controls (Supplementary Table 24).

Baseline clinical prediction models achieved moderate performance (AUC of 0.63 ± 0.05, sensitivity of 0.65 ± 0.07 and specificity of 0.54 ± 0.08). The addition of any of the omic feature sets did not improve performance and in some cases resulted in worse performance (Supplementary Tables 15–19). Based on the ‘delta’ timepoint with 5 proteins as an example, there was no statistically significant difference in discrimination performance between the POAF score and either the clinical model (p = 0.36) or the combined clinical plus omic model (p = 0.88; Supplementary Figure 6). As the omic models gave no improvement over the clinical models for AF, we did not undertake the further analyses performed for AKI (feature importance, selection consistency and decision curve analysis).

### Mendelian randomisation

Only the proteomic models for AKI showed any improvement in discrimination over the clinical models (albeit non-significant), so MR was restricted to proteins and AKI. Fourteen proteins met the selection criteria: 13 whose perioperative change differed between AKI cases and controls and VEGFA, which was selected in 88% of cross-validation folds of the best-performing postoperative model (Supplementary Tables 11 and 20). Cis instruments were available for 13 of them (Supplementary Table 25) with seven proteins instrumented by a single variant and six by two to four independent variants. No variant within 100 kb of TNF reached p < 5 x 10^-8^ in SCALLOP (smallest p = 0.004) or deCODE, so TNF was analysed only as an outcome.

The primary MR analysis did not show strong evidence of causal effects of genetically predicted protein levels on postoperative AKI (all uncorrected p > 0.05; Figure 7 Panel A, Supplementary Table 26). Confidence intervals were wide for several proteins and did not exclude moderate effects in either direction. The minimum detectable odds ratios at 80% power ranged from 1.11 to 4.45 per SD depending on the protein (Supplementary Table 26). In the renal function analysis, genetically higher FGF-23 was associated with lower eGFR (−2.5% (95% CI –3.7 to –1.2%) per SD increase; p = 9.7 x 10^-5^; FDR = 0.001), as was genetically higher FGF-21 (−0.55% (95% CI −0.95% to −0.15%) per SD increase; p = 0.007; FDR = 0.045). The other 11 proteins showed little evidence of effect on eGFR (Figure 7 Panel B, Supplementary Table 27).

**Figure 7.**
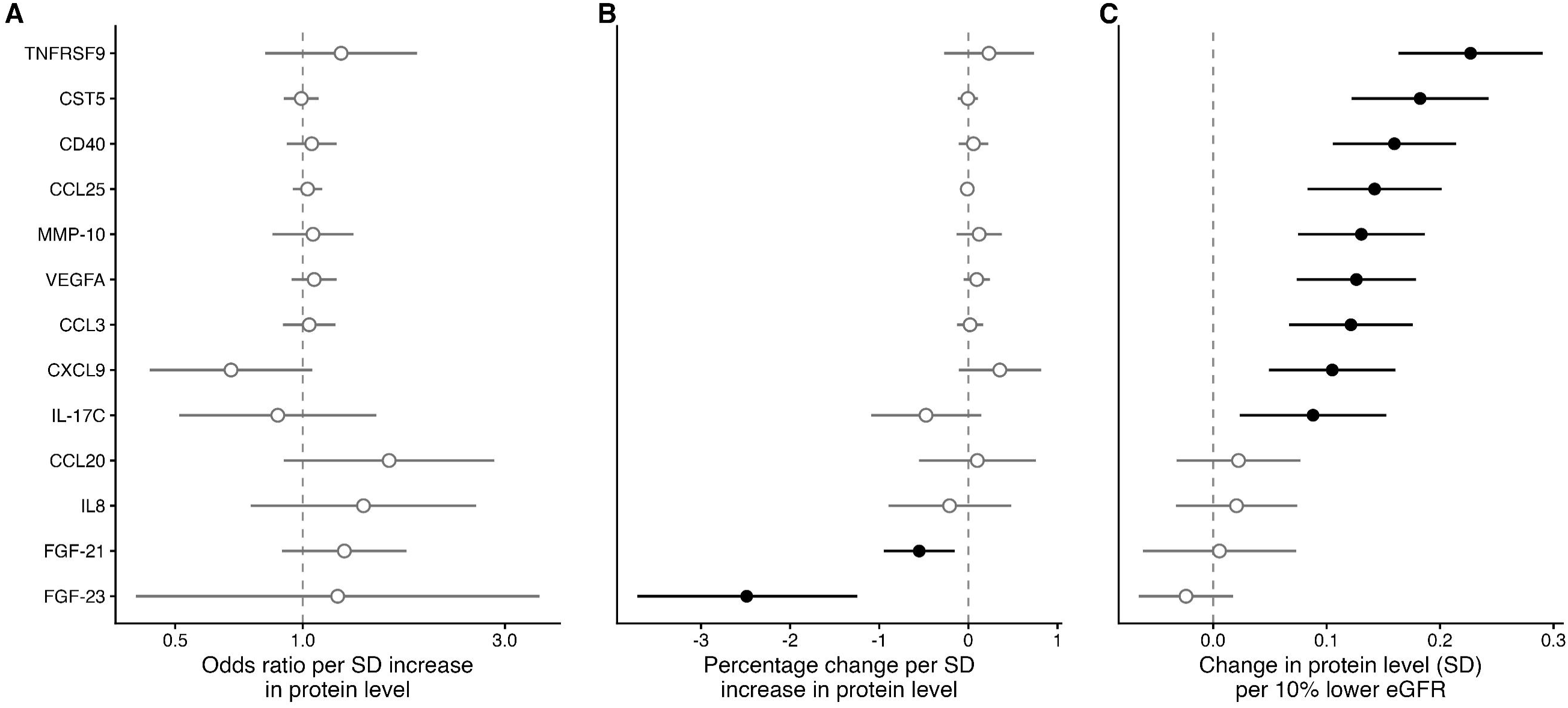
Mendelian randomisation estimates linking circulating proteins with postoperative acute kidney injury (AKI) and kidney function. (A) Effect of genetically predicted protein levels on postoperative AKI, as odds ratio per standard deviation (SD) higher protein. (B) Effect of genetically predicted protein levels on estimated glomerular filtration rate (eGFR), as percentage change in eGFR per SD higher protein. (C) Effect of genetically predicted lower eGFR on protein levels, as SD change in protein per 10% lower eGFR. Points are Wald ratio or inverse-variance weighted (IVW) estimates; error bars are 95% confidence intervals. Filled points have a false discovery rate (FDR) < 0.05. TNF is not shown because it could not be instrumented for the forward analyses (A and B).

In the reverse analysis, no variant reached genome-wide significance in the postoperative AKI GWAS (smallest p = 8.3 x 10^-7^). The 16 independent variants at p < 5 x 10^-6^ (mean F-statistic 22.9) showed no significant associations between genetic liability to postoperative AKI and the level of any protein (all uncorrected p > 0.05; Supplementary Table 28, Supplementary Figure 7). By contrast, genetically lower eGFR was associated with higher levels of 9 of the 14 proteins (Figure 7 Panel C, Supplementary Table 29). Weighted median estimates agreed in direction (all p < 0.05), and the MR-Egger intercept showed no evidence of directional pleiotropy (all p ≥ 0.15), although there was evidence of heterogeneity for TNFRSF9, CST5, CCL25, CXCL9 and IL-17C (Cochran’s Q p < 0.05).

## Discussion

In this study we found that adding serum proteomic data measured after surgery to routine clinical variables was associated with a modest improvement in discrimination for postoperative acute kidney injury (AKI) after cardiac surgery. The improvement over a clinical model did not reach statistical significance after correction for multiple testing, although the combined model was better calibrated and showed a small but consistent net benefit on decision curve analysis. Expressing protein levels as change from baseline did not improve prediction further. Omic data measured before surgery did not improve on preoperative clinical risk factors, which provide a reasonable baseline for risk stratification but cannot capture individual biological responses to the surgical insult. Our findings suggest that postoperative protein levels, which reflect both pre-existing differences and the acute biological response to surgery, may provide additional information about AKI not captured by static variables alone, potentially allowing a move toward a near real-time assessment of subclinical injury. However, the contrasting results for atrial fibrillation (AF) suggest that this does not apply equally across organ systems.

The five proteins in the best-performing postoperative AKI model (CXCL9, CD40, TNFRSF9, VEGFA and CCL25) were inflammatory and immune-signalling proteins rather than classical markers of renal injury. Separating preoperative level from perioperative change showed that proteins differed between cases and controls in three broad ways. CXCL9, CD40 and TNFRSF9, which were selected in almost all postoperative models, were already higher in cases before surgery and rose further after it, suggesting a primed immune system whose response surgery amplified. VEGFA differed between cases and controls both before and after surgery but not in perioperative change, suggesting a stable pre-existing difference. CCL25, alongside other proteins including FGF-23, MMP-10, CCL20 and IL-17C, did not differ before surgery and reflected the response to surgery alone; these were favoured by the ‘delta’ models. Even for proteins that differed before surgery, preoperative measurement did not improve on clinical variables whereas postoperative measurement gave numerically better discrimination, reinforcing the concept of surgery as a ‘stress test’ which unmasks underlying biological vulnerabilities [38]. The differences in perioperative change between cases and controls did not appear to be explained by cardiopulmonary bypass: adjusting for procedure type, on- versus off-pump surgery and bypass duration barely altered the estimates, and no protein’s perioperative change was associated with bypass exposure or duration.

Mendelian randomisation (MR) helps to interpret these signals. We found no genetic evidence that higher levels of these proteins cause postoperative AKI, nor that genetic liability to AKI changes their levels. However, genetically lower kidney function was associated with higher levels of nine of the 14 proteins taken forward for MR, including all five proteins in the best-performing postoperative model. Most are small proteins or soluble receptors that are cleared by glomerular filtration, so part of their greater perioperative rise in AKI cases may reflect reduced clearance as filtration falls, rather than an inflammatory process that drives renal injury [39]. This supports their value as early markers of declining renal function, which is the purpose of the predictive models, but argues against treating them as therapeutic targets for AKI prevention without further evidence. Several of the proteins that were higher in cases before surgery are among those that increase with lower renal function, so part of this pre-existing signal may reflect reduced renal functional reserve (RFR) [40], which preoperative creatinine, included in every model, would already partly capture.

Of the proteins that reflected the response to surgery alone, FGF-23 and MMP-10 are the most directly linked to the kidney. Although they added little to the postoperative model, their greater postoperative rise in cases may mark a transition from a generalised stress response to early renal cellular injury. Circulating FGF-23 is known to increase rapidly in AKI [41], often preceding other biomarkers such as creatinine and neutrophil gelatinase-associated lipocalin (NGAL), and is associated with greater risk of severe AKI, need for renal replacement therapy and mortality after cardiac surgery [42,43]. FGF-23 also shared a distinct MR pattern with FGF-21, a related endocrine member of the FGF family: genetically higher levels of each were associated with lower eGFR, whereas lower eGFR was not associated with higher levels of either. This suggests both are more than markers of filtration, although the findings rest on a single genetic variant for each protein, the FGF-21 effect was small, and the estimates for effects on AKI were too imprecise to be informative. MMP-10 is induced within the tubular epithelium during acute kidney injury and appears to protect against cellular damage by promoting tubular repair and regeneration [44]. Two further response pattern proteins also have established links to kidney injury. Plasma IL-8 measured two hours after cardiopulmonary bypass predicted subsequent AKI independently of preoperative creatinine [45], and CCL20 is upregulated in renal tissue in AKI with urinary levels associated with severity [46].

More broadly, many of the proteins that differed between cases and controls, including CXCL9 and CD40 from the postoperative model, are linked to leucocyte recruitment, consistent with the established role of leucocyte trafficking and proinflammatory signalling in renal ischaemia-reperfusion injury and postoperative AKI [47–49]. Like FGF-23 and MMP-10, CCL20 increased postoperatively in both groups but significantly more so in cases, suggesting an exaggeration of the normal inflammatory response. By contrast, CD40 (already higher in cases before surgery) and CCL3 rose in cases whilst falling or remaining stable in controls. These patterns suggest that AKI risk is defined not only by the magnitude of the inflammatory response, but, for some proteins, by a failure to down-regulate that response postoperatively, although the MR findings suggest that reduced renal clearance may contribute to these patterns.

Despite evidence of inflammation playing a role in both postoperative AKI and AF after cardiac surgery [4,5], our multiomic models demonstrated a notable divergence in predictive performance between the two complications. Whilst postoperative protein levels were associated with AKI and gave numerically higher discrimination than clinical variables alone, multiomic data provided no incremental benefit in predicting AF and in some cases degraded performance relative to the clinical model. Clinical variable models for AF also showed generally worse performance than those for AKI. This supports the concept of postoperative AF in the context of cardiac surgery as a distinct clinical entity driven more by local factors such as direct surgical manipulation and atrial substrate than the systemic biomarker profiles captured by these assays or indeed routine clinical variables measured at the time of surgery [2,50].

Similarly, the lack of predictive power in metabolomic models for either outcome, despite observed shifts in response to surgery, is potentially informative. The widespread disruption of metabolism, including branched-chain amino acid and lipid pathways, likely represents a universal metabolic storm induced by the surgical episode [51], including cardiopulmonary bypass; no metabolic sub-pathway was specifically enriched in AKI after adjustment for bypass and correction for multiple testing. This widespread noise may overwhelm specific metabolic signals associated with localised organ injury, suggesting that whilst the metabolome is highly sensitive to the insult of surgery, it may be less specific to the complications of AKI and AF.

From a translational perspective, the ideal tool would identify patients preoperatively to allow prospective modifications to anaesthetic and surgical management [52]. We found additional omics do not provide meaningful predictive signal at this stage, suggesting any additional risk present in molecular profiles is already manifest in established clinical risk factors such as preoperative creatinine. The net benefit of the postoperative proteomic model on decision curve analysis was instead achieved with a single postoperative sample, without the paired preoperative measurement needed to model change. However, evidence suggests that clinician prediction of cardiac surgery-associated AKI at the postoperative timepoint can be effective [53]. The benefit of additional omics data at this point might therefore lie less in prediction than in earlier identification of impending AKI. This is of value given that serum creatinine, and hence estimated glomerular filtration rate, are delayed surrogates of renal function and can take days to increase [54]. Renal impairment is often masked by compensatory increased function in undamaged areas, creating a blind spot in the immediate postoperative period where injury may be active but undiagnosed [3,54]. The accuracy of clinician prediction in the postoperative period improves over time [53], so additional data modalities which begin to provide ‘early detection’ rather than ‘prediction’ might bring that peak in performance closer to time zero. There is evidence from randomised controlled trials that initiation of “KDIGO bundles” in response to early postoperative biomarker changes can reduce the frequency of cardiac surgery-associated AKI and the severity of AKI after both cardiac and non-cardiac surgery [55,56] suggesting there is potential value in earlier identification in the critical window before the exhaustion of RFR leads to an overt rise in creatinine [40].

A further possibility is that perioperative omic change could inform not only whether a complication will occur, but what its course is likely to be. Binary prediction treats AKI or AF as a single event, yet the reality of clinical decision making is more nuanced: whether to intervene early with renal replacement therapy [57], or whether new-onset AF is likely to resolve or persist [58]. We could not evaluate these complication trajectories in the current study: only two participants received haemofiltration, only a single postoperative creatinine value was available for each individual, and data on AKI duration and AF resolution were not recorded.

The primary limitation of this study is the sample size, which likely constrained our power to reach statistical significance under the burden of multiple testing correction, particularly for metabolomic features. The limited sample size also meant tuning hyperparameters during model development was not feasible. As this was a secondary study of an existing dataset, there are clinical variables which may be beneficial but were not collected, for example details on anaesthetic interventions or serial creatinine measurements.

Postoperative creatinine was included in AKI models at the postoperative and delta timepoints. As this value may also contribute to the KDIGO definition of AKI, its inclusion introduces a risk of outcome leakage and may overstate the performance of both the clinical and combined models. However, excluding it would have produced an unrealistically weak comparator, since this measurement would be available to clinicians, and to any model applied in practice, at the postoperative timepoint. Only two participants met the KDIGO serum creatinine criteria on their paired pre- and postoperative values (Supplementary Table 23), and perioperative change in creatinine did not discriminate between cases and controls, suggesting that the postoperative measurements were taken before the creatinine rise used to diagnose AKI and are unlikely to have introduced meaningful outcome leakage.

Whilst the timepoints of measurement available (2 and 24 hours postoperatively for metabolomics and proteomics respectively) captured significant shifts, intermediate or later timepoints might reveal different signatures which we were not able to observe. The sample was enriched for AKI and AF cases and so the performance of predictive models may be inflated. Whilst we adjusted for incidence rates in our decision curve analysis, prospective external validation in an unselected cardiac surgery cohort is needed to confirm any findings before clinical implementation. Rates of postoperative AF and AKI after cardiac surgery vary with ethnicity [59,60], but these data were missing in a large proportion of cases so could not be considered. The AKI case definition included KDIGO stages 1–3. Whilst the best-performing model assigned higher probabilities to cases of greater AKI severity, including between stage 1 and stage 2–3, case numbers at stage 2–3 were limited (n = 26) so this should be regarded as hypothesis-generating. We trained baseline clinical predictive models using routinely-available data but the ideal assessment would also evaluate model performance against real-world clinician prediction and behaviour. Finally, the CCS used as a comparator for AKI predicts need for dialysis, so performance would be expected to be reduced for predicting any stage of AKI.

The Mendelian randomisation analyses also have limitations. The UK Biobank AKI GWAS was relatively small (2,999 cases) and so the primary analysis cannot rule out small or moderate effects. There were no genome-wide significant variants in that source GWAS, so reverse estimates for AKI rely on weaker instruments selected at a relaxed threshold; without sample overlap, weak instruments bias estimates towards the null [61], and a larger postoperative AKI GWAS would strengthen both the forward and reverse analysis, though we are not aware of any such study. Seven proteins were instrumented by a single cis variant, so pleiotropy could not be assessed in the protein-to-trait direction, and colocalisation was not performed. The eGFR analyses reflect lifelong differences in kidney function, largely in people without kidney disease, rather than an acute fall in filtration after surgery. Finally, protein levels were measured on different platforms (Olink in SCALLOP and this study, SomaScan for FGF-23 in deCODE).

## Conclusions

In conclusion, serum omic data measured before cardiac surgery did not improve prediction of AKI or AF over routine clinical variables. Models incorporating postoperative inflammatory protein levels showed a modest, non-significant improvement in discrimination over clinical models for postoperative AKI, and a small net benefit on decision curve analysis; modelling change from baseline gave no further gain. Mendelian randomisation suggests that several of the proteins behind this signal rise as a consequence of reduced kidney filtration rather than causing AKI, consistent with their role as early markers of renal dysfunction. No such improvement was seen in predicting AF and metabolomic data did not improve discrimination for either outcome despite showing evidence of a global response to surgery. These findings highlight a potential pathway toward precision perioperative medicine in which postoperative protein levels, alongside baseline risk, could flag impending AKI before creatinine rises and so guide earlier intervention. Future research in larger cohorts with serial omic and creatinine values and longer-term complication trajectories would allow this to be tested using continuous or time-to-event modelling rather than binary classification.

## Declarations

### Ethics approval and consent to participate

The OMACS study was approved by the East Midlands – Nottingham 2 Research Ethics Committee (REC reference 14/EM/1222), and all participants gave written informed consent for data storage and use for future research. The Metabolon metabolomic data were generated under an additional ethics approval (North West – Preston Research Ethics Committee, REC reference 19/NW/0101). The additional assays and analyses performed as part of this study were approved by the University of Bristol Faculty of Health Sciences Research Ethics Committee (Olink proteomic assays reference 23407; Nightingale Health metabolomic assays reference 28273). The Mendelian randomisation analyses used published summary statistics from studies with their own ethical approval and participant consent. The study was conducted in accordance with the Declaration of Helsinki.

### Consent for publication

Not applicable.

### Availability of data and materials

The following OMACS datasets are available to bona fide researchers from the University of Bristol data repository, data.bris: core study dataset https://doi.org/10.5523/bris.18v63q9dxh0ww2d3q93ek1med1; Metabolon metabolomic data https://doi.org/10.5523/bris.10clubt9s63va2klm07emecvcy. Olink proteomic data and Nightingale metabolomic data have been deposited in data.bris, DOI will be available on publication.

Summary statistics for the Mendelian randomisation analyses are available as follows: postoperative acute kidney injury GWAS: https://doi.org/10.5523/bris.3fx0cqayhj7c72p32pe1at43wq; inflammatory proteins from the SCALLOP consortium: GWAS catalog (https://www.ebi.ac.uk/gwas/) accessions GCST90274766–GCST90274847; FGF-23 from deCODE genetics: https://www.decode.com/summarydata/; creatinine-based estimated glomerular filtration rate (eGFR): https://ckdgen.imbi.uni-freiburg.de/datasets/stanzick-et-al-2021/.

Analysis code is available at https://github.com/raarmstrong/omacs-multiomics-aki-af (archived version https://doi.org/10.5281/zenodo.24756638) under the MIT license.

## Authors’ contributions

RAA: study design, data analysis, preparing first and subsequent drafts of the paper; PY: study design, drafting paper; BG: study design, drafting paper; GMK: study design, drafting paper; TRG: study design, drafting paper.

## Data Availability

The following OMACS datasets are available to bona fide researchers from the University of Bristol data repository, data.bris: core study dataset https://doi.org/10.5523/bris.18v63q9dxh0ww2d3q93ek1med1; Metabolon metabolomic data https://doi.org/10.5523/bris.10clubt9s63va2klm07emecvcy. Olink proteomic data and Nightingale metabolomic data have been deposited in data.bris, DOI will be available on publication.
Summary statistics for the Mendelian randomisation analyses are available as follows: postoperative acute kidney injury GWAS: https://doi.org/10.5523/bris.3fx0cqayhj7c72p32pe1at43wq; inflammatory proteins from the SCALLOP consortium: GWAS catalog (https://www.ebi.ac.uk/gwas/) accessions GCST90274766-GCST90274847; FGF-23 from deCODE genetics: https://www.decode.com/summarydata/; creatinine-based estimated glomerular filtration rate (eGFR): https://ckdgen.imbi.uni-freiburg.de/datasets/stanzick-et-al-2021/.
Analysis code is available at https://github.com/raarmstrong/omacs-multiomics-aki-af (archived version https://doi.org/10.5281/zenodo.24756638) under the MIT license.

## Acknowledgements

We are grateful to the patients who took part in the OMACS study and to the OMACS study team at the Bristol Heart Institute. Thanks also to Professor N Timpson and Dr L Corbin at the University of Bristol, without whose support this work would not have been possible.

