## Supplementary Figures for "Using longitudinal perioperative multiomics to predict acute kidney injury and atrial fibrillation after cardiac surgery"

### Supplementary Figure 1

Calibration plot for best-performing postoperative combined proteomic model (elastic net, k=10). Top panel: observed proportion with AKI against mean predicted probability in ten equal-sized groups of participants. Error bars are 95% confidence intervals, the dashed line represents perfect calibration. Bottom panel: distribution of predicted probabilities in cases (orange) and controls (blue) averaged over cross-validation folds. They are shown before correction to the population incidence, so they reflect the study's approximately 50% prevalence. Calibration intercept −0.009, slope 0.83, Brier score 0.184, expected calibration error 0.066

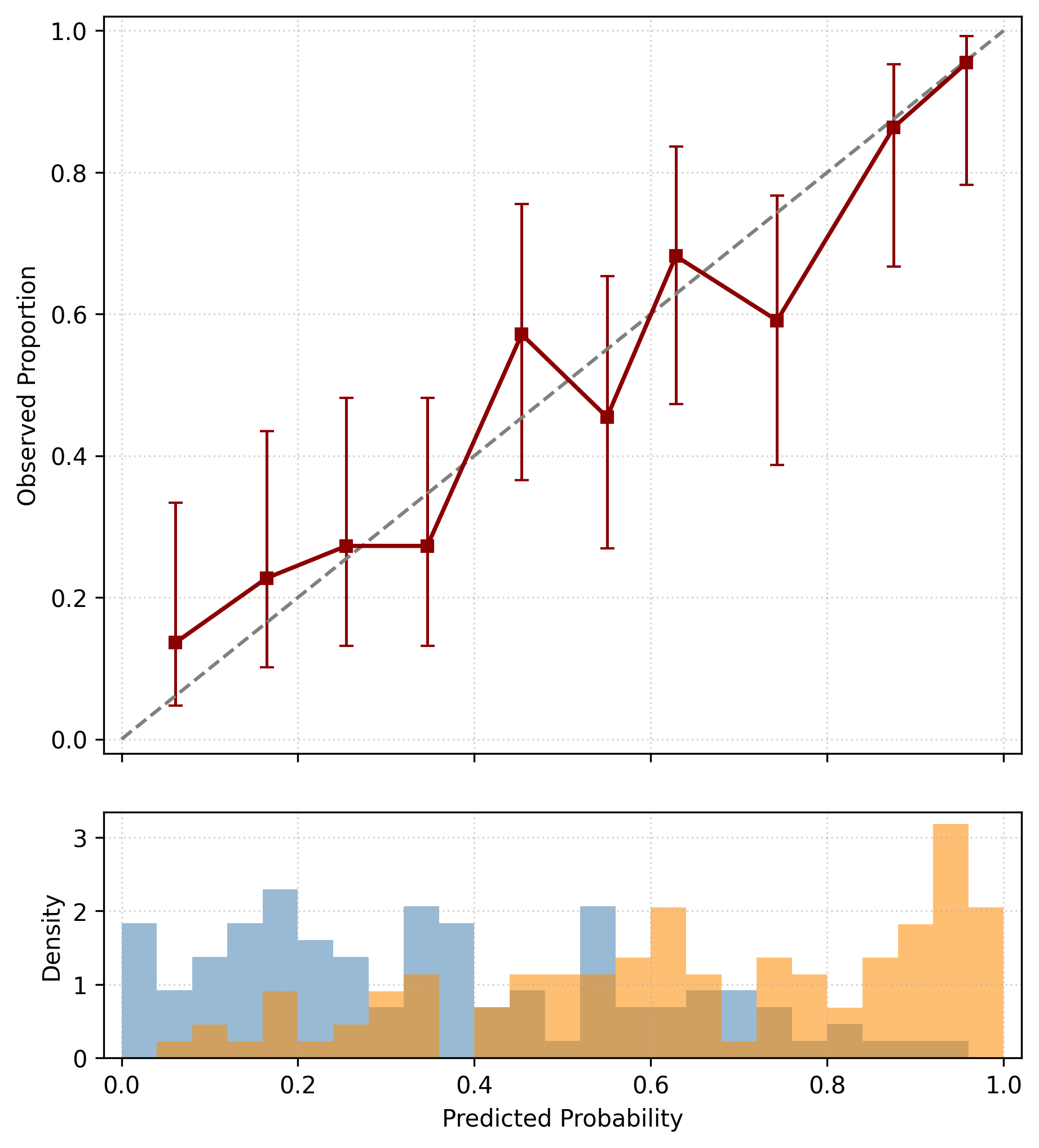

### Supplementary Figure 2

SHAP summary plot of postoperative combined model for AKI (elastic net, k=5) showing top 20 features by importance. Cardiopulmonary bypass features combined into composite ‘cardiopulmonary bypass’ feature.

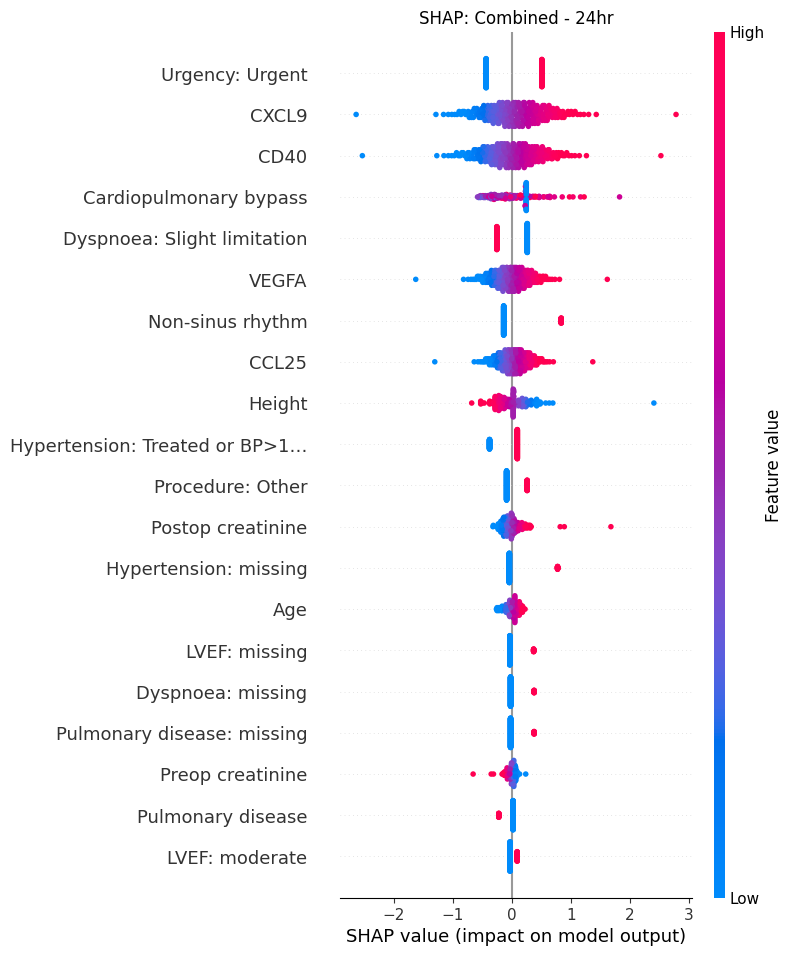

### Supplementary figure 3

SHAP summary plot of ‘delta’ combined model for AKI (random forest, k=10) showing top 20 features by importance.

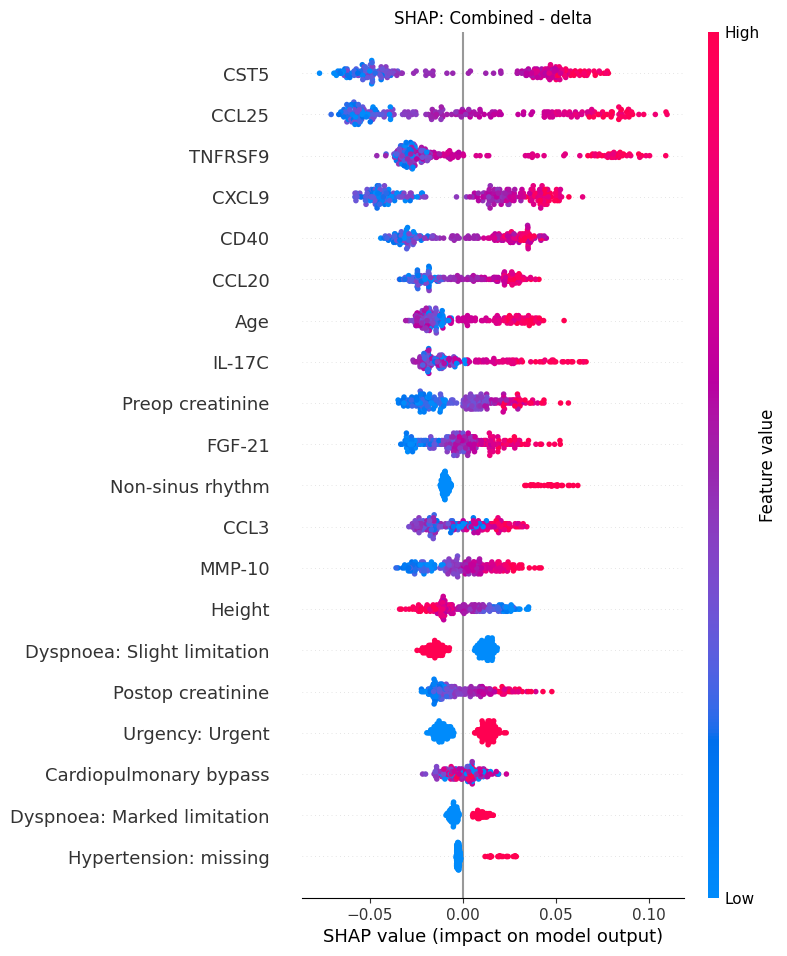

### Supplementary Figure 4

Density plot of predicted probability of acute kidney injury in controls (green), AKI Stage 1 (blue) and AKI Stage 2–3 (red) from the best-performing postoperative model.

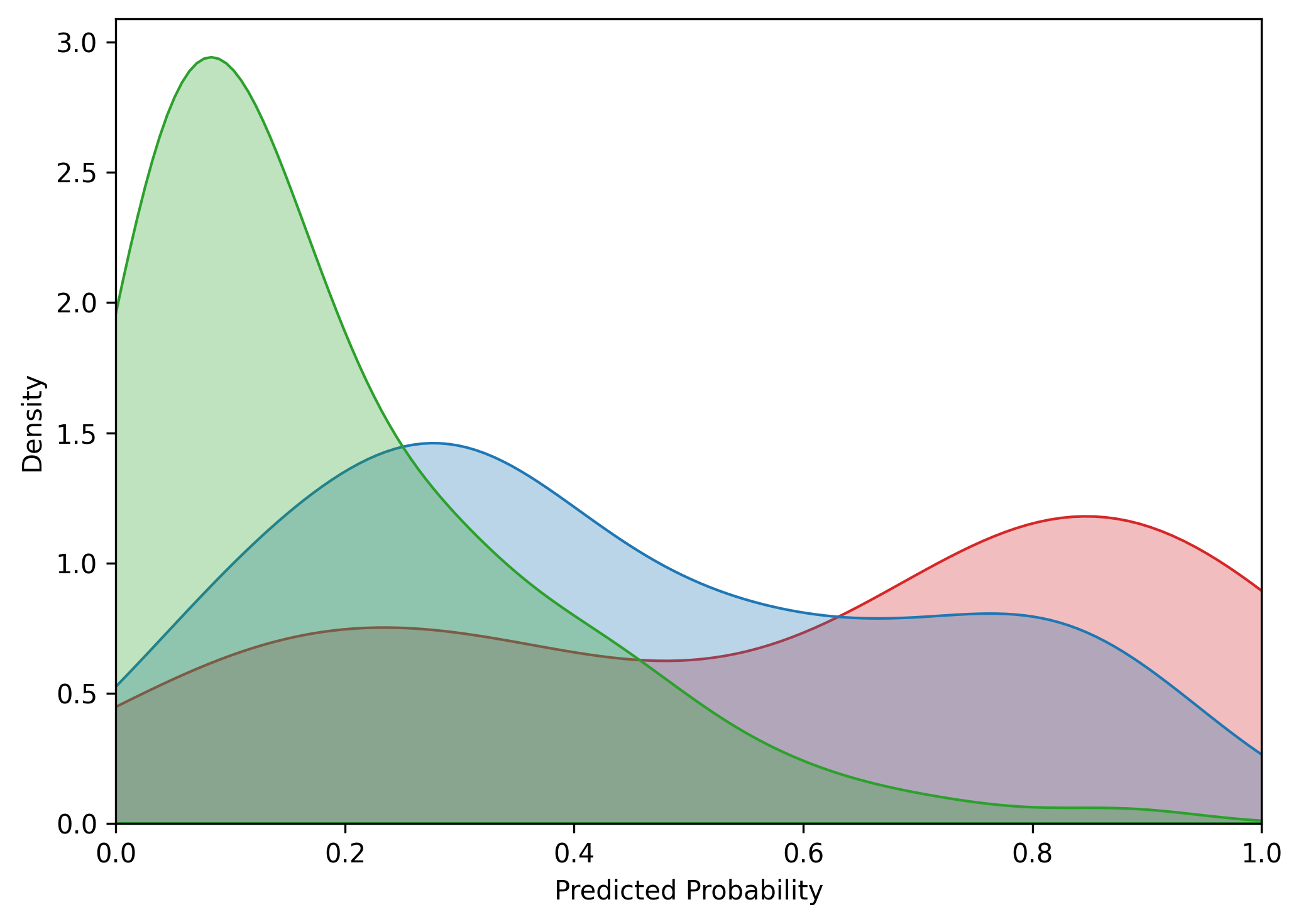

### Supplementary Figure 5

Decision curve analysis for postoperative acute kidney injury. Green line: combined clinical and proteomic model at the delta timepoint. Blue dashed line: clinical model at the same timepoint. Dotted black line: treat all. Solid black line: treat none

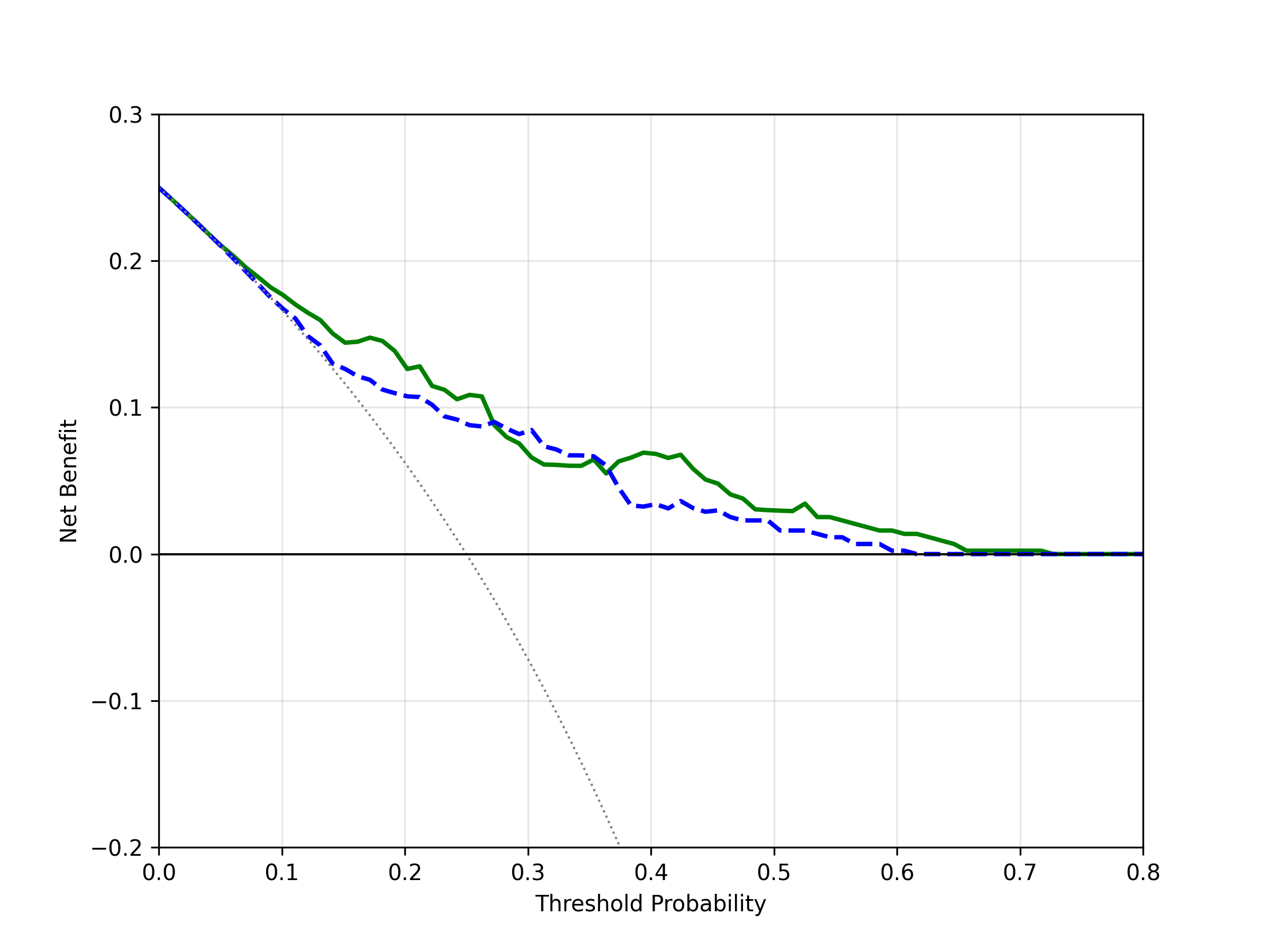

### Supplementary Figure 6

Receive operating characteristic curves for POAF score (green dashed line), baseline clinical predictive model (blue dot-dash line) and ‘delta’ proteomics model (red line). The grey dotted line represents an area under the curve of 0.5.

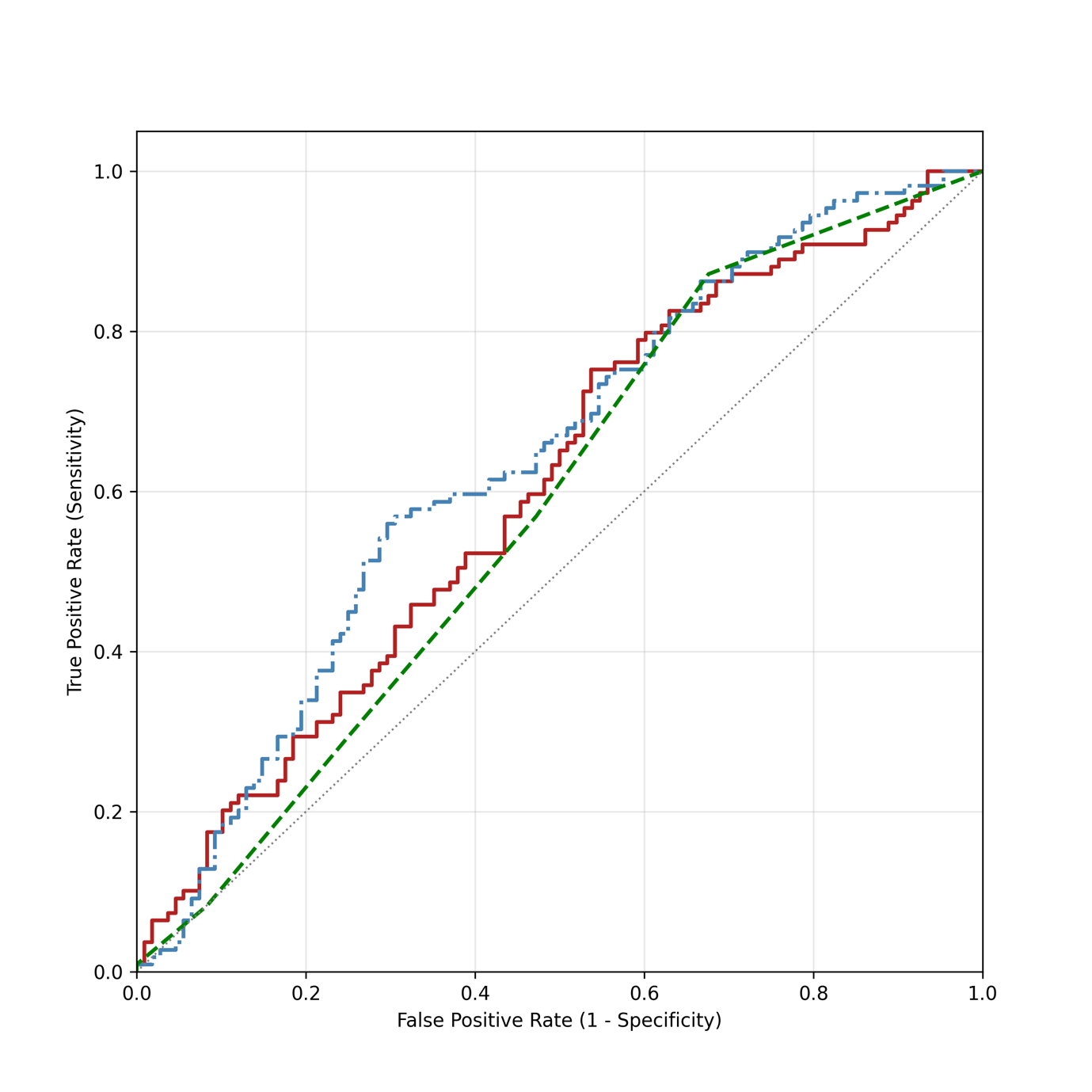

### Supplementary Figure 7

Mendelian randomisation estimates for the effect of genetically liability to postoperative acute kidney injury on protein levels. Points are inverse-variance weighted estimates expressed as the standard deviation change in protein level per doubling in the genetic odds of postoperative acute kidney injury; error bars are 95% confidence intervals.

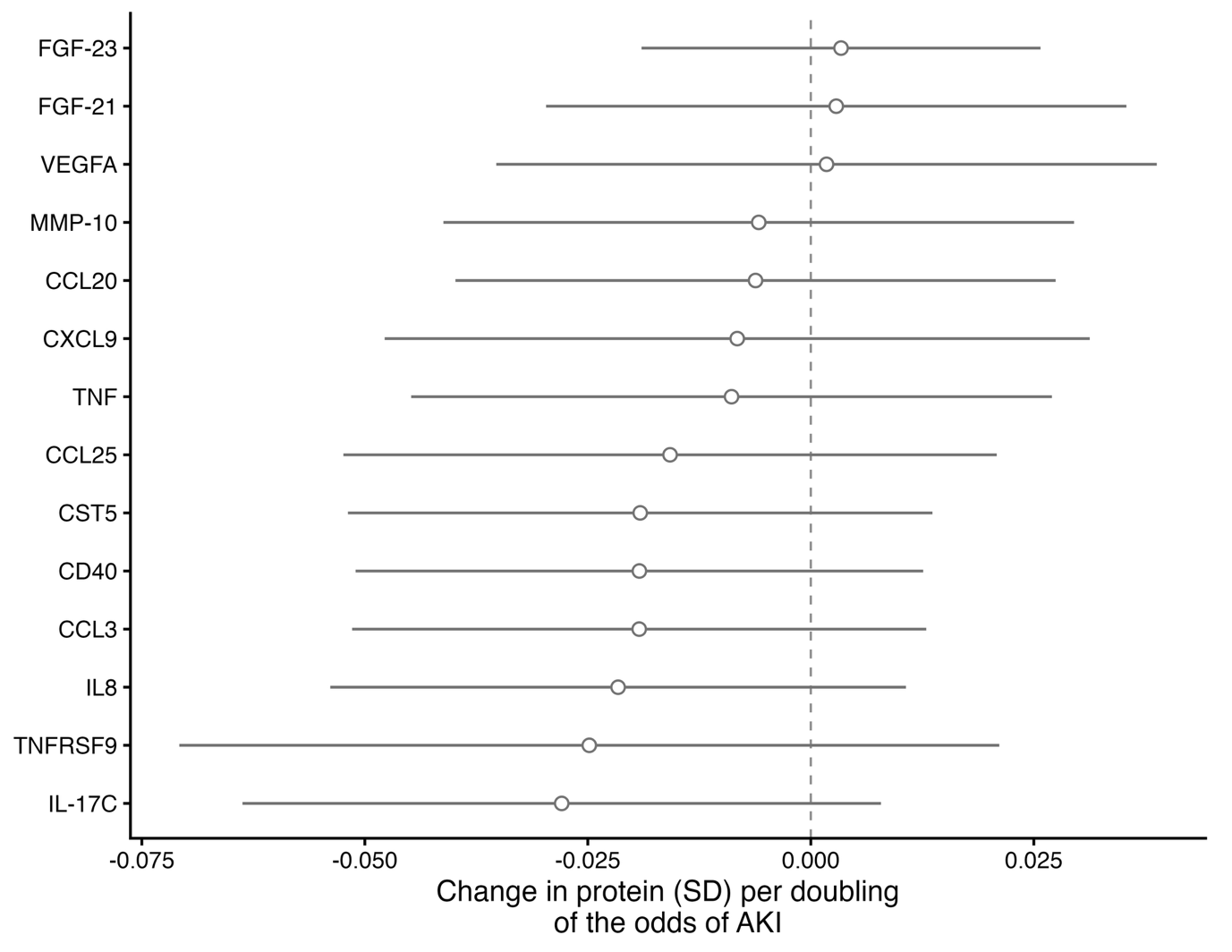
